# PATCH: Patient-specific Archetypal Treatment-effect Contextualization of Heterogeneity in Tuberculosis

**DOI:** 10.64898/2026.12.12.26370321

**Authors:** Ethan Wu, Caleb N. Ellington, Nicholas Ho, Matthew Solomon, Vanathi Gopalakrishnan, Kushal Patel, Benjamin J. Lengerich, Eric P. Xing

## Abstract

Knowing how treatment response varies across patients is central to precision medicine, yet machine learning treatment models often generalize poorly. We introduce PATCH (Patient-specific Archetypal Treatment-effect Contextualization of Heterogeneity), an interpretable contextualized machine-learning model that learns each patient’s treatment-response model as a mixture of a small set of shared patient archetypes. Applied to tuberculosis across 10,653 culture-positive cases, 335 context features, and eight feature groups, PATCH identifies five reproducible treatment-response profiles and contextual risk factors for death or treatment failure. Resistance class organizes the patients who do well, with each responder profile associated with a regimen pattern and low rates of recorded death or failure. However, treatment failure is distributed across comorbidity, region, and bacillary burden with no single axis dominant. This prognostic structure holds in later TB Portals cases and transfers, in a seven-feature harmonized model, to the Brazilian national registry (n = 298,900), where the HIV-enriched profile is the highest-risk group in both cohorts and stratifies risk more sharply than resistance class. PATCH represents each registry patient as an interpretable mixture of treatment-response archetypes.

## Introduction

Personalizing treatment depends on how response varies from one patient to the next. Tuberculosis (TB) is a good test case, as it remains the leading infectious cause of death worldwide, and its high patient response heterogeneity has made treatment selection more consequential and complex.^1^ TB therapy is typically delivered through standardized regimens that are stratified primarily by bacterial resistance class.^2-4^ Classical machine learning models of TB outcomes usually estimate one population average for each drug. Unfortunately, these approaches have two major limitations.

First, the status quo that TB outcome is determined by resistance is becoming increasingly contested. Prior studies indicate that comorbidity and treatment history are associated with unsuccessful treatment outcomes in drug-resistant tuberculosis.^5,6^ In some drug-resistant cohorts, substance use is also associated with unsuccessful treatment outcomes. Whether an undernourished patient derives less benefit from a regimen than a well-nourished one, or whether substance use modifies the efficacy of BPaL (Bedaquiline, Pretomanid, and Linezolid),^7^ remains unquantified.

Recent multimodal machine-learning work on TB has focused on outcome prediction rather than treatment effects.^8^ A recent integrated analysis of 7,750 patients with multidrug- or rifampicin-resistant TB combined HIV, age, low body mass index, smoking and disease extent into a baseline risk score.^9^ A regimen flagged as being “associated with failure” may simply reflect that it is preferentially given to sicker patients, a form of confounding by indication that observational population-based prediction models do not resolve. Outcome prediction does not estimate how a drug’s efficacy varies across patients. Knowing that a patient is likely to have bad outcomes does not necessarily indicate to a healthcare provider what to change. Knowing that undernutrition or substance use blunts a specific antibiotic’s efficacy does, because it points to a change in the regimen.^10^

Second, real-world TB data is hard to model because a particular patient usually only receives one of many possible treatment regimens. This structure makes it difficult to recover patient-specific treatment effects from population-average models. A basic plug-in estimator, which splits patients by context and compares regimens within each group, does not work in this setting because most contexts contain very few patients or none. Encoding context lets a model pool patients with similar context, which allows estimation where splitting by context is not possible.

Here we introduce PATCH (Patient-specific Archetypal Treatment-effect Contextualization of Heterogeneity), an interpretable framework that addresses both limitations within a single model. PATCH is a contextualized model.^11-14^ Rather than one global model, PATCH learns how drug coefficients vary as a function of patient context. Each patient receives a context-conditioned coefficient vector, while the whole population is described by one coherent model that brings these individualized models together. Fitting a separate coefficient vector to each patient would overfit, so PATCH factors these context-conditioned coefficients through a small set of shared archetypes.^15,16^ This shared basis lets the model learn the fundamental axes of patient responses, and then “patch” these archetypes together into an individualized treatment model.

Thus, PATCH simultaneously yields (i) per-patient drug coefficients, (ii) interpretable treatment-response subtypes that are learned from treatment responses, rather than just clustering risk factors alone, and (iii) a quantitative map of how each drug’s association with outcome varies with the observed contextual risk factor.

Using the TB Portals dataset, we applied PATCH to 10,653 culture-positive TB cases and identified five recurring treatment-response subtypes.^17^ We examined how resistance class, HIV status, bacillary burden, comorbidities and region distinguished these subtypes, and how drug-outcome associations varied across patient contexts. We also evaluated whether the subtypes’ prognostic ordering persisted in a temporal hold-out and an independent Brazilian registry. PATCH provides a framework for studying this variation and generating testable hypotheses about which patients may benefit differently from the same treatment.

## Results

### Overview of PATCH

PATCH is a contextualized machine learning model. Unlike a standard model, which fits one set of coefficients for all patients, a contextualized model lets the coefficients change with each patient’s context as a learned function.^18^ In PATCH, each patient’s drug coefficients are a weighted mix of a small number of shared archetypes, with weights set by the patient’s context (Fig. 1a–c). We applied PATCH to 10,653 culture-positive TB cases from the NIH TB Portals, with 335 context features in eight feature groups and the first recorded regimen (26 drug indicators). We then tested PATCH on later cases and on Brazil’s national registry (Fig. 1d). A negative outcome was death during treatment or treatment failure (Methods).

**Figure 1.**
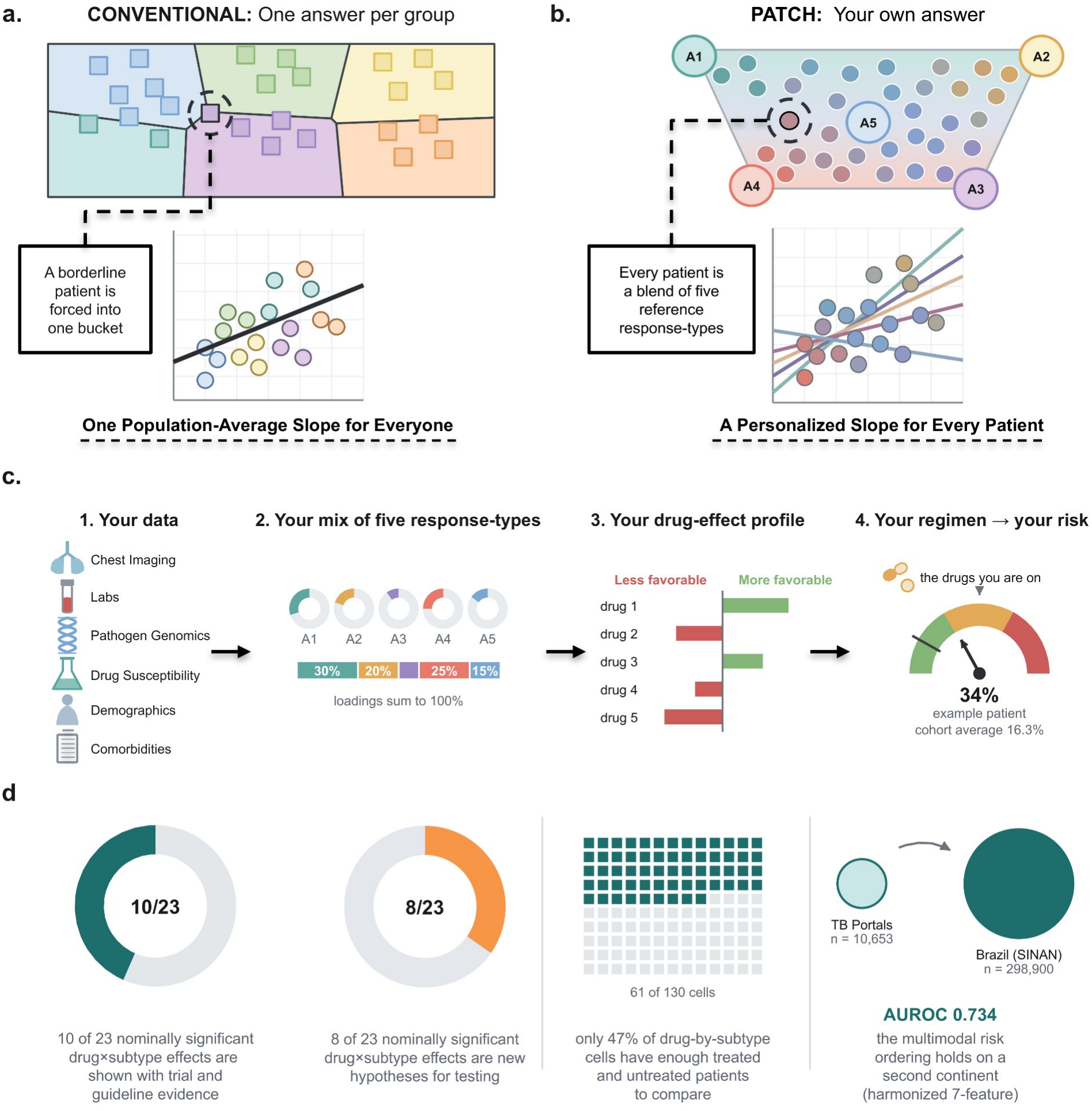
Overview of PATCH. A patient’s context C and first recorded regimen line X enter a contextualized logistic model, logodds(Y | X, C) = X · β(C) + μ(C), whose context-conditioned coefficient vector is factored through K = 5 shared archetypes, β(C) = Z(C) · A with loadings Z(C) = softmax(M · C + q), where q is the learned encoder bias. Archetypes, subtypes and context effects are derived from this single fitted model, and feature-group contributions are computed from it. (a) A conventional model fits one population-average slope, so a borderline patient is forced into one group. (b) PATCH gives each patient a personalized slope as a blend of five reference response types. (c) Worked example for one illustrative patient, from patient data to archetype loadings, a drug-association profile and predicted risk. (d) Summary of the main results. Ten of the 23 nominal drug × subtype associations are directionally consistent with trial and guideline evidence, 8 are new hypotheses, 61 of 130 cells pass the marginal treatment-overlap audit, and the harmonized risk model transfers to Brazil (AUROC 0.734).

### Resistance class separates the good-prognosis subtypes, whereas failure spans several feature groups

Across 10,653 TB cases, PATCH identifies five context-treatment response archetypes. Because the archetypes are fit to the outcome, they group patients by how context changes the drug coefficients and baseline risk, so two patients with very different profiles can share an archetype if their contexts shape the drug coefficients the same way.

Each patient’s context maps through the encoder to a five-dimensional loading over these archetypes, and assigning each patient to the dominant archetype yields five balanced subtypes (Fig. 2a,b; Table 1). Three subtypes have favorable outcomes (4 to 8% died or failed, against 16% across the cohort) and are distinguished mainly by resistance class (drug-sensitive, mixed-spectrum resistant and multidrug-resistant (MDR) disease). In the other two, 34 to 35% died or failed.

**Table 1.** Five treatment-response subtypes. HIV prevalence is highest in the two failure subtypes, with a cohort mean of 9.2% (n = 983). Figures use shorter labels, resistant responders for mixed-spectrum resistance responders, MDR responders for MDR-predominant responders, high-burden / regional for high-burden / regional failure and severe-resistant / HIV for HIV-enriched severe-resistance failure. **XDR, extensively drug-resistant**.

| Subtype | Cases | Died or failure % | HIV % | Defining Profile |
|---|---|---|---|---|
| Drug-sensitive responders | 2771 | 4.5% | 4.0% | 81% drug-sensitive |
| Mixed-spectrum resistance responders | 2231 | 4.6% | 3.7% | 48% MDR, 16% XDR, 19.5% drug-sensitive |
| MDR-predominant responders | 1659 | 8.0% | 5.5% | 76% MDR, 5.8% XDR, 1.4% drug-sensitive |
| High-burden / regional failure | 2036 | 34.0% | 14.4% | 67% Ukraine |
| HIV-enriched severe-resistance failure | 1956 | 34.9% | 20.7% | 30% XDR |

**Figure 2.**
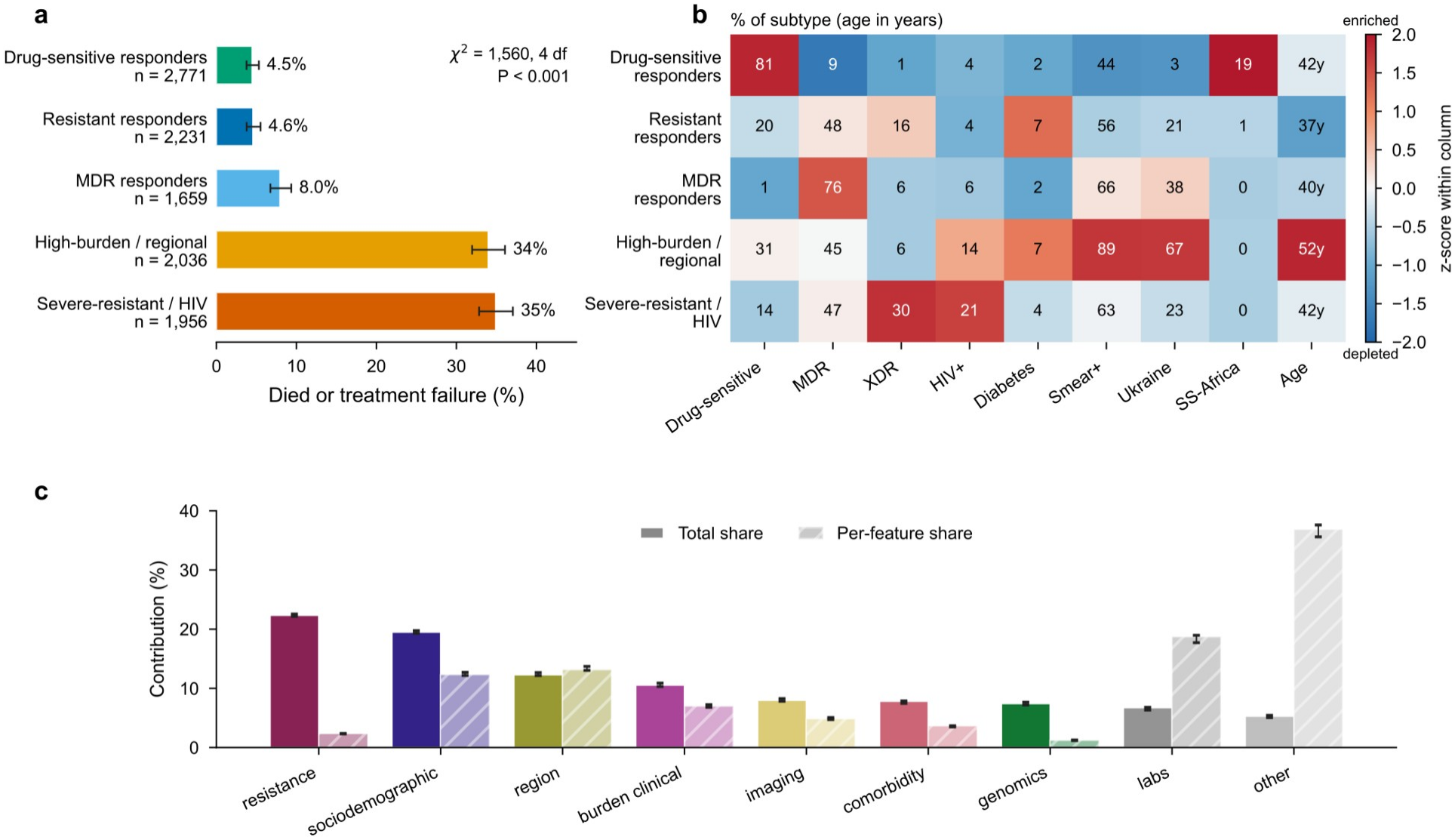
Treatment-response subtypes. (a) Unfavorable-outcome (died/failure) rate for the five subtypes. (b) Defining z-scored context profile of each subtype. (c) Feature-group attribution, reported as total and per-feature contributions to subtype assignment. Panels use the short subtype names given with Table 1. In b, SS-Africa denotes sub-Saharan Africa. In c, genomics denotes M. tuberculosis lineage, labs denotes baseline laboratory data and other denotes the residual fields of Table 2. Error bars show Wilson 95% confidence intervals in a and 2.5th to 97.5th percentile intervals over 50 permutation rounds in c.

In the observed culture-conversion refit, patient-level assignment is moderately stable (mean adjusted Rand index 0.52 across six seeds, and 0.58 across six seeds in the died/failure model, Supplementary Fig. S1a). Patients near subtype boundaries move between adjacent subtypes, and the mixed-resistant responders had a lower assignment consensus than the other subtypes (≈0.45, Supplementary Fig. S1b). The clinical profiles of the subtypes are more stable than the patient-level assignments. When subtypes are matched across initializations by profile, each subtype’s died-or-failure rate reproduces to within 0.09 and its drug-effect profile to a cosine similarity of at least 0.87 across all six seeds. Hungarian-matched profiles agree far more closely than randomly paired profiles (mean cross-seed cosine 0.97 versus 0.62, and matched failure-rate difference 0.017 versus 0.183), and the matched pairing is the unique optimum among all 120 possible bijections in each of the five seed-to-reference comparisons (Supplementary Fig. S1c,d). The profiles are also unchanged across entropy weights (λ = 0.3, 1 and 3), with in-sample area under the receiver operating characteristic curve (AUROC) of 0.839 to 0.840 (Supplementary Fig. S2a,b).

**Table 2.** Feature-group contributions to the subtype structure. The feature counts span the full 335-dimensional context. “Other” is a residual bucket of two unassigned laboratory and registration fields, not a ninth feature group. Shares are the mean of five full-data permutations, and Fig. 2c shows intervals over 50 rounds.

| Feature group | Features | Total Contribution % | Per-feature % |
|---|---|---|---|
| Resistance/DST | 134 | 22.4% | 2.3% |
| Sociodemographic | 22 | 19.5% | 12.3% |
| Region | 13 | 12.3% | 13.1% |
| Bacillary burden/clinical | 21 | 10.6% | 7.0% |
| Radiology/imaging | 23 | 8.0% | 4.8% |
| Comorbidity | 30 | 7.8% | 3.6% |
| *M. tuberculosis* lineage | 85 | 7.4% | 1.2% |
| Baseline laboratory | 5 | 6.7% | 18.7% |
| Other (residual) | 2 | 5.3% | 36.8% |
| Total | 335 | 100% | 100% |

We therefore refer to five recurring treatment-response profiles.

MDR and mixed-resistant patients form good-prognosis subtypes, most likely because they received regimens matched to their antibiotic resistance. In the MDR-responder subtype, for example, 64% received bedaquiline-containing regimens, compared with 33% of the cohort. Resistant TB in these subtypes is therefore associated with good outcomes, and resistance class remains central to regimen choice.

The two failure subtypes have more comorbidity, mainly HIV co-infection (14.4% and 20.7%, against 3.7 to 5.5% in the responder subtypes, Table 1), and the high-burden regional subtype is 67% from Ukraine. We interpret this heavy regional concentration as reflecting the health system that delivers care, not patient-specific biology or nationality.

These results indicate that resistance is most likely what physicians use to select treatments. Each resistance-defined subtype has a characteristic regimen pattern and good recorded outcomes.

Actual patient treatment failure concentrates instead on axes that providers do not tailor the treatment to. Patients who fail are not defined by missed resistance alone, but also by other feature groups such as region and comorbidities (e.g., HIV). These are contexts in which similar regimens are associated with worse outcomes. This pattern is consistent with regimen selection being effectively matched to resistance class, while the drivers of failure (region, comorbidity, HIV and bacillary burden) are not yet addressed by equivalent tailoring.

PATCH also estimates how drug associations vary with context, so it can be used to ask whether failure in these subtypes partly reflects a regimen that does not suit the patient. It estimates which treatment contrasts are associated with better outcomes in a given subtype, and the positivity audit shows which of those comparisons have enough treated and untreated patients. These estimates generate testable hypotheses, such as whether the high-burden regional subtype would benefit from a shorter or restructured course, or whether different antibiotics would work better for patients with HIV.

### No single feature group dominates the subtype structure

To quantify each feature group’s contribution, we permuted its features and measured the disruption to subtype assignment (Table 2, Fig. 2c). Resistance is the largest contributor in aggregate (22.4%), largely because it carries the most features (134 of 335). On a per-feature basis it is among the weakest (2.3%), whereas regional and sociodemographic context contribute 13.1% and 12.3% per feature. These shares argue against a purely resistance-centric view of TB treatment response. We treat the per-feature shares as approximate. Although reported with narrow 95% permutation intervals (50 permutations; Fig. 2c), they still divide a joint, correlated permutation importance by raw feature count, and a residual two-feature “other” bucket (lab/registration fields not assigned to a feature group) is too small to rank reliably.

The same pattern is visible in a UMAP of the per-patient archetype loadings. Colored in turn by subtype, resistance class, HIV status, bacillary burden, and region, the map shows that the subtype structure mixes several feature groups (Fig. 3a–e).

**Figure 3.**
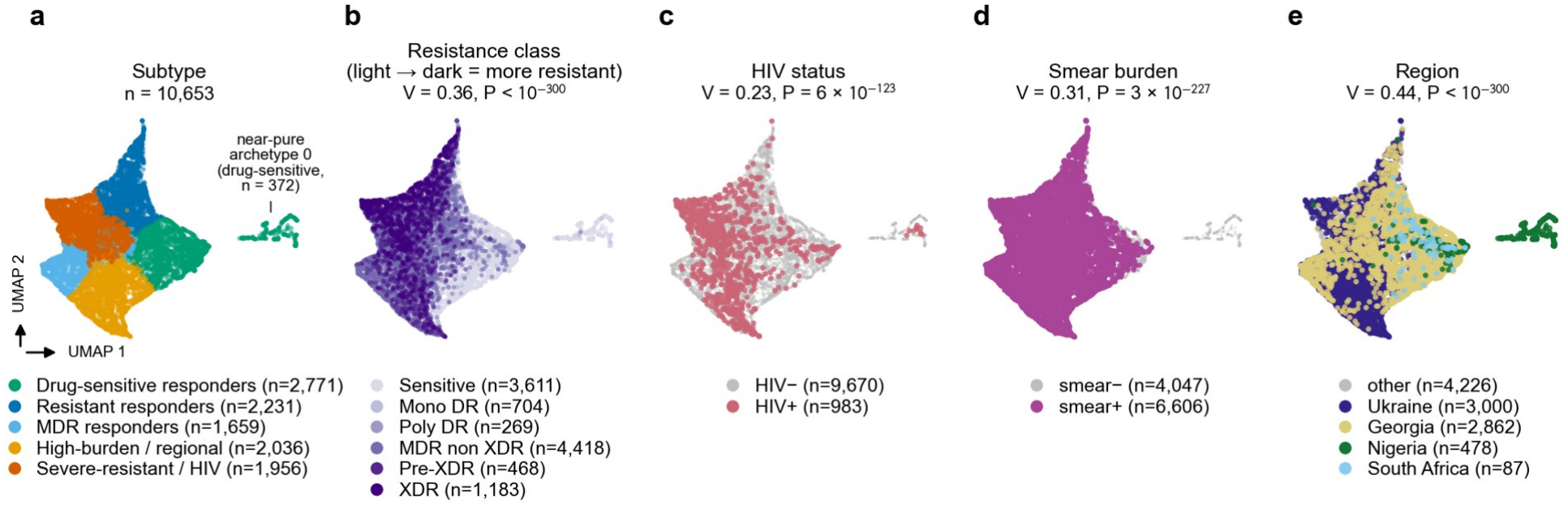
Learned geometry. UMAP of the per-patient archetype loadings, colored in turn by subtype, resistance class, HIV status, bacillary burden, and region. UMAP used 30 neighbors, minimum distance 0.3 and a fixed seed, for display only. In panel d, smear− includes 369 cases with unknown baseline smear. V is Cramér’s V between each coloring and subtype (χ^2^ test). In panel e, V is computed on individual countries before they are grouped for display.

### Treatment associations vary with patient context

For each recorded drug, PATCH estimates a coefficient that depends on the patient’s context. We write this set of drug coefficients as *β* (*C*), where *C* is the patient’s context vector. Comparing *β* (*C*) across interpretable patient characteristics gives a heatmap of how each drug’s association with outcome changes from one type of patient context to another (Fig. 4a, drug-centered atlas in Supplementary Fig. S3).

**Figure 4.**
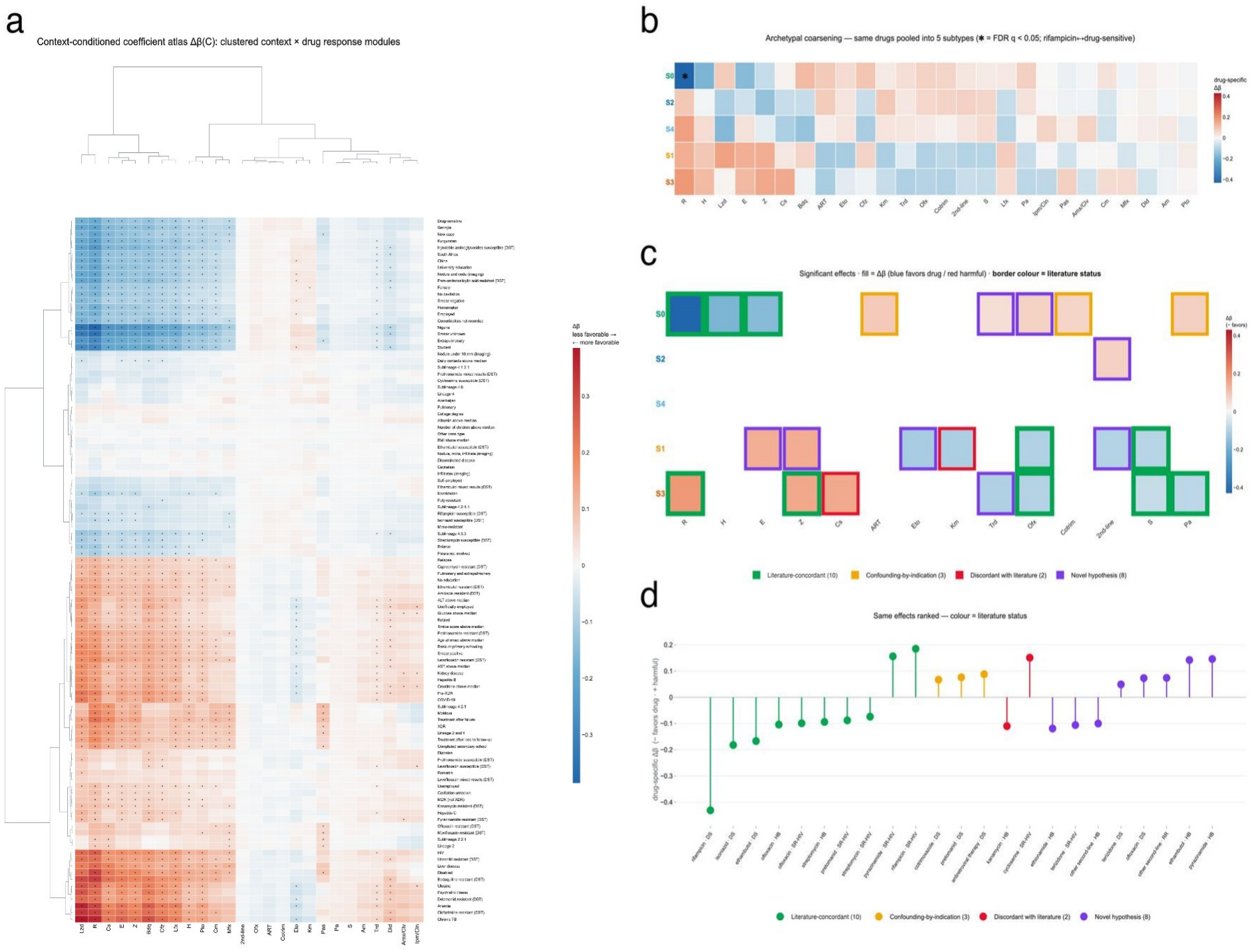
Context-conditioned treatment-response associations and post hoc literature triage. (a) The context-conditioned coefficient-contrast atlas Δβ(C) across interpretable context indicators, complemented by a drug-centered view in Supplementary Fig. S3, with dots marking cells passing the unadjusted bootstrap sign-stability screen. (b) The same drug associations coarsened into the five subtypes, with Benjamini–Hochberg FDR and only rifampicin↔drug-sensitive surviving. (c) The 23 nominally significant associations as a significance-masked heatmap, each cell bordered by its evidence status, concordant background, confounding by indication, discordant as coded, or novel. (d) The same 23 associations ranked and colored by evidence status (ten concordant background, three confounding by indication, two discordant as coded and eight novel). The variance decomposition of β(C), drug-specific approximately 54% versus responsiveness gradient approximately 46%, is reported in Methods. S0 to S4 denote drug-sensitive responders (S0, DS), high-burden / regional failure (S1, HB), mixed-spectrum resistance responders (S2, RR), HIV-enriched severe-resistance failure (S3, SR-HIV) and MDR-predominant responders (S4). Drug abbreviations in b and c are defined in Supplementary Fig. S3.

Of the interaction variation, 54% is drug-specific and 46% is a uniform responsiveness gradient across drugs that reflects prognosis. We report the two components separately so that high risk is not mistaken for a need for a different drug.

Of 130 subtype-by-drug cells in the heatmap, 23 are nominally significant (Fig. 4b–d), about 3.5 times more than the 6.5 expected under random independence. A correlation-preserving rotation null gives a mean of 6.5, standard deviation 3.6, and one-sided empirical p approximately 0.0007 (Supplementary Fig. S4). Only rifampicin in drug-sensitive disease survives false-discovery-rate correction, with Δβ = −0.43 and q < 0.001. This rifampicin result is directionally consistent with a known first-line effect and can act as an internal positive control (88% of drug-sensitive responders received rifampicin, against 13 to 38% in the other subtypes).

We compared the 23 nominally significant drug-by-subtype hypotheses with trial and guideline evidence.^3,7,19,20^

Ten of these hypotheses are directionally consistent with prior published evidence. Similar to known literature, rifampicin, isoniazid, and ethambutol have more favorable recorded associations in drug-sensitive disease. Ofloxacin and streptomycin are more favorable in both failure profiles, and pretomanid is more favorable in the HIV-enriched profile, whereas rifampicin and pyrazinamide have less favorable associations in the HIV-enriched severe-resistance failure profile. This is expected, as first-line drugs are often inadequate in resistant disease.

Three additional cells may reflect confounding by indication. PATCH finds that antiretrovirals, co-trimoxazole, and pretomanid have less favorable recorded associations in the drug-sensitive subtype, although co-trimoxazole reduced mortality in a trial of HIV-infected adults treated for TB.^21^ This discrepancy is most likely due to confounding and sample size. Fewer than 1% of drug-sensitive patients received each of these drugs, and the positivity audit below flags all three cells as near-deterministic.

Two associations were classified as discordant with background evidence (kanamycin in the high-burden subtype and cycloserine in HIV-enriched severe-resistance failure),^22,23^ and these need further checking. Terizidone is a cycloserine prodrug, so the cycloserine result may reflect differences in recording, prescribing or patient selection and not a pharmacological difference.

The remaining eight nominally significant subtype-drug pairs are new hypotheses, with no direct match in the evidence we reviewed. Four are in the high-burden / regional failure subtype (pyrazinamide and ethambutol unfavorable, ethionamide and other second-line drugs favorable) and one is in the HIV-enriched severe-resistance failure subtype (terizidone favorable). The other three are unfavorable (ofloxacin and terizidone in drug-sensitive responders, and other second-line drugs in mixed-spectrum resistance responders). We offer these as a prioritized list for prospective testing, each with its effect size, direction and subtype.

A positivity audit was used to check whether each subtype-by-drug cell has enough treated and untreated patients to compare (Methods). Sixty-one of 130 cells (47%) pass this marginal audit, including 8 of the 23 nominal associations, and the three cells flagged as possible confounding by indication all fail. We therefore treat these and all other associations as potential hypotheses.

### The prognostic ordering transfers to an independent national registry

We evaluated transport to Brazil using the national SINAN notification system. SINAN contains 298,900 confirmed pulmonary cases from the 2015 to 2019 annual files closed as cure, death or failure, with 10.4% died or failure, 10.2% HIV-positive among the 249,925 with a recorded result, 0.5% rifampicin-resistant, median age 38 years and 30.1% female. The harmonized feature space included a class-based rifampicin-resistance proxy, HIV, diabetes, baseline smear, age, sex, and case type. TB Portals resistance classes were mapped to this proxy, whereas Brazil used an Xpert rifampicin field. Missing HIV status and baseline smear were set to the Brazil cohort mean and a standard first-line regimen was assigned to all Brazilian patients. The transferred model had AUROC 0.734 (Fig. 5a). Subtype risk in Brazil ranged from 2.8 to 29.8%, and the harmonized model’s HIV-enriched profile had the highest risk in both cohorts (29.5% in TB Portals and 29.8% in Brazil, Fig. 5b). Because so little rifampicin resistance is recorded in Brazil, the resistance-responder axis could not be tested, and this analysis supports transfer of the prognostic ordering only.

**Figure 5.**
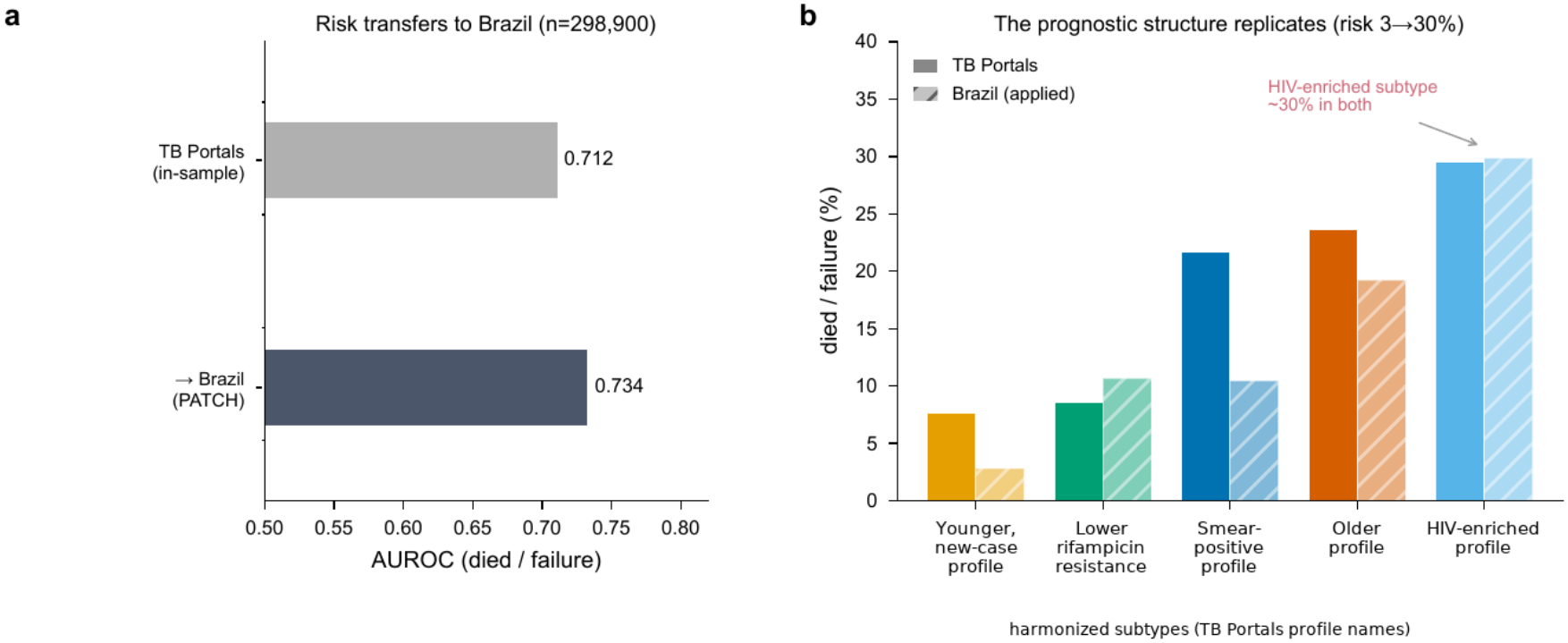
External validation on the Brazilian national registry (SINAN, n = 298,900). (a) Discrimination of the harmonized PATCH model in TB Portals (in-sample AUROC 0.712) and after transfer to Brazil (external AUROC 0.734). (b) Per-subtype died/failure risk after applying the TB-Portals-learned context → subtype map to Brazil. The harmonized model’s HIV-enriched profile is the highest-risk group in both cohorts. Profiles in b come from the separately fitted seven-feature harmonized model.

Within TB Portals, training on 7,368 cases registered through 2020 and testing on 3,285 later cases gave AUROC 0.767, or 0.766 after train-only preprocessing. Leave-one-country-out AUROC was 0.62 to 0.76 in countries with at least 30 events (Supplementary Fig. S5a,b).

PATCH was able to predict outcome about as well as the tuned concatenated logistic baseline. The two had similar AUROC point estimates under historical nested cross-validation (with overlapping bootstrap CIs, Supplementary Fig. S5c,d), and canonical PATCH also provides interpretable structure. In the primary assessed-outcome validation, five fixed patient-grouped repeats with train-only preprocessing gave mean AUROC 0.8042 for PATCH, 0.8026 for C-only, 0.6696 for X-only, and 0.8078 for fixed concatenated logistic regression (paired PATCH-minus-concatenated difference −0.0036, 95% patient-bootstrap CI −0.0075 to 0.0005). On the prespecified secondary endpoint, observed sustained culture conversion (8,979 cases), PATCH exceeded all three comparators in every repeat, with mean AUROC 0.907 versus 0.898 for concatenated logistic regression (paired difference +0.009, 95% patient-bootstrap CI +0.006 to +0.012). A fixed-horizon day-60 culture sensitivity (2,024 cases) went the other way, with mean AUROC 0.656 for PATCH versus 0.716 for concatenated logistic regression (Supplementary Data 1).

We do not treat AUROC of outcome prediction as the main criterion, because it mixes patient prognosis with treatment-assignment patterns. The regimen vector alone predicted died or failure with AUROC 0.65 in the historical TB Portals cohort, 0.67 in the assessed-outcome validation and at chance by construction in Brazil, where every patient is assigned the same regimen, so the shared discrimination is largely prognostic.

## Discussion

We developed PATCH, a contextualized machine learning model that uses shared archetypes to estimate context-conditioned regimen associations in TB registry records.

PATCH yields per-patient drug coefficients, treatment-response subtypes, and a map of how each drug’s association varies with context. Each patient’s model is a weighted mix of five archetypes, and each archetype is a readable drug-coefficient signature, so the model is interpretable for each patient.

The results of PATCH were directionally consistent with much of established TB pharmacology. PATCH learned that rifampicin, isoniazid and ethambutol were favored in drug-sensitive disease, fluoroquinolones and pretomanid in resistant and HIV-enriched disease, and first-line agents had less favorable associations in the patients in which they are already known to fail. The three effects we flagged as possible confounding by indication all fail the model’s own positivity audit, as do 15 of the 23 nominal effects, so we report all of them as hypotheses rather than findings. PATCH organizes patients by treatment response rather than by risk, and no single feature group dominates the subtype structure.

PATCH recovers both established risk factors (HIV, bacillary burden, comorbidity and resistance class) and suggests drug-by-subtype hypotheses that could inform clinical decisions for TB. Drug-sensitive, mixed-spectrum resistance, and MDR-predominant patients form responder profiles whose recorded regimen patterns are associated with good outcomes. Failure is distributed across smear-defined burden, region, HIV, comorbidity, and resistance, not along a single resistance axis.

This provides support to an already growing literature that argues that TB outcome is not purely based on antibiotic resistance class.^5,6,9^

With this in mind, we propose three uses for PATCH. First, patients in the two failure profiles, of whom 34% died or failed in TB Portals, are reasonable candidates for intensified monitoring, adherence support, and management of comorbidity and nutrition. Because failure has several drivers, a resistance-only flag identifies fewer of the patients who died or failed, so a practical screen should add bacillary burden, HIV status and region to resistance class. In decision-curve analysis, PATCH’s risk gave a net-benefit gain of 0.04 over resistance-class stratification across the 10 to 30% risk band (Fig. 6). At a 20% threshold, PATCH flags 107 of the 163 patients per 1,000 who died or failed, and resistance class flags 41. Against a seven-feature clinical logistic model the internal gain is smaller (0.025), and in Brazil the two show similar net benefit (Supplementary Fig. S6), so this use rests on the risk ordering rather than on the archetypes themselves.

**Figure 6.**
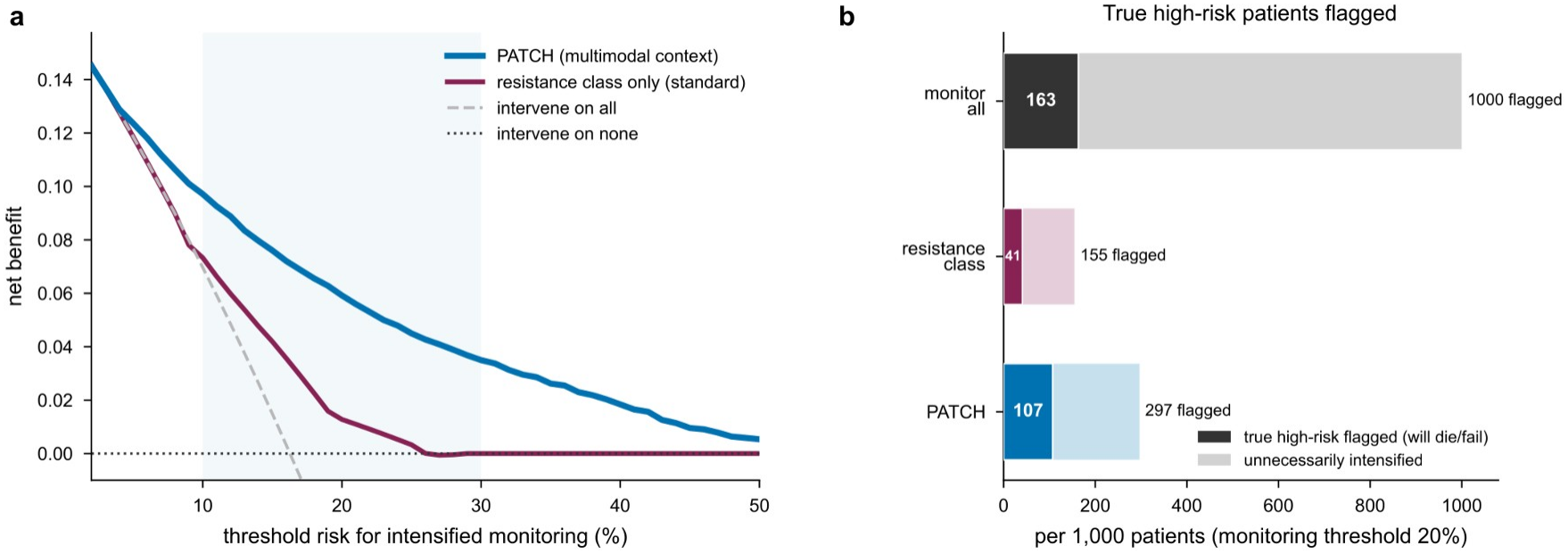
Decision-analytic risk targeting. (a) Decision-curve net-benefit analysis for targeting intensified monitoring. PATCH’s risk yields higher net benefit than resistance-class stratification across the 10–30% risk band (shaded). (b) Patients flagged per 1,000 at a 20% risk threshold. PATCH flags 297, including 107 of the 163 who died or failed, versus 155 and 41 for resistance class (out-of-fold AUROC 0.79 versus 0.62). Internal TB Portals cohort.

Second, the HIV-enriched profile argues for closer attention to these patients. It was the highest-risk group in both registries despite very different resistance prevalence, which supports integrated TB and HIV case management as a hypothesis for programmatic evaluation. Because the context-to-subtype map can be locked before enrollment, it could also serve as a prognostic stratification factor in potential clinical trials for TB patients.

Third, PATCH can suggest which drugs to test in which patients. For each subtype and drug, it estimates whether receiving that drug is linked to better or worse outcomes. Twenty-three of these links reach nominal significance, about 3.5 times more than chance would produce. Because they come from observational records, they cannot show that a drug works, but they can show which comparisons are worth testing in trials. PATCH recovers an association consistent with a known effect, rifampicin linked to better outcomes in drug-sensitive TB, which serves as an internal check. The positivity audit shows which comparisons have enough treated and untreated patients (61 of 130 cells). Comparing each link with trial and guideline evidence sorts it as directionally consistent with prior evidence, possibly explained by who receives the drug, discordant with background evidence, or without a direct match. This gives a short, ranked list of drug-by-subtype hypotheses for prospective testing, including eight new ones.

This study has a few limitations. It is retrospective and built on incomplete registry records, and recorded regimen associations could be confounded by indication. These limitations mainly apply to the drug associations, not to the risk ordering of the profiles, which held out of time and in Brazil. The subtypes are learned from context under the treatment-response objective, so they are response-context profiles rather than unsupervised phenotypes, and patients near subtype boundaries can change assignment even though the five profiles recur. TB Portals is drawn mostly from former-Soviet countries. The external validation dataset was from Brazil, where rifampicin resistance is rare. Therefore, the external validation tests the harmonized prognostic ordering and not the resistance-driven responder profiles. Validation in high-HIV cohorts in Africa and Asia, and prospective testing, are needed before the profiles guide treatment. The models learned are not causal. Conditioning on context does not remove confounding by treatment propensities, so the drug associations may be biased.

In summary, PATCH is a personalized machine learning framework for context-conditioned treatment-response modeling. For TB it provides a stratifier of the risk of death or treatment failure, a reproducible response-profile map and a ranked list of hypotheses for clinical trials.

## Methods

### Cohort

We included NIH TB Portals patients with at least one interpretable positive culture in the observed record. We kept conditions with at least one recorded regimen line that had a parsed drug and a defined resistance class. This gave 10,653 condition records (TB cases) from 10,441 patients. The cohort is mainly adult pulmonary TB (median age 41 years, IQR 32 to 52, 26.7% female). Of the cases, 34% have drug-sensitive disease, 41% multidrug-resistant (MDR) disease, 11% extensively drug-resistant (XDR) disease, and the remainder Mono-DR, Poly-DR or Pre-XDR disease. HIV prevalence is 9.2%. The culture requirement excludes culture-negative cases and underrepresents paucibacillary, pediatric and extrapulmonary disease. Resistance is represented by general classes and per-drug drug-susceptibility testing (DST) context, not by an isoniazid-specific endpoint. The outcome, died or failure, combines two registry treatment outcomes. Died means death recorded during treatment. Failure means that the regimen did not cure the patient (for example, cultures stayed positive) and was stopped or changed. For the historical profile analyses, the outcome is died or failure recorded on any regimen line (prevalence 16.3%). Conditions without a recorded death or failure, including loss to follow-up and missing outcomes, were coded as non-events. Re-scoring with the full WHO unfavorable composite, which includes loss to follow-up, keeps the subtype ordering. The analysis endpoint remains *died* or *failure*.

### Patient context

C is the patient context vector. For each case, it is a vector of 335 features (written ci in the model below), and over the cohort it is a matrix with one row per case. The 335 features remain after we removed zero-variance columns, all-missing columns and hemoglobin (an ablation showed that hemoglobin did not affect the subtype structure). The eight feature groups are resistance class and per-drug susceptibility testing, comorbidity, bacillary burden and clinical variables, radiology, baseline laboratory data, socioeconomic and demographic variables, region, and M. tuberculosis lineage. Numeric features are median-imputed and standardized. Categorical features are one-hot encoded with an explicit missing category. X has 26 drug indicators from the first recorded regimen line, in record order, for the 25 drugs with at least 1% prevalence and one pooled indicator for any rarer drug. The regimen-line eligibility check uses any recorded line, so an eligible condition can have an all-zero X row if its first line is empty. Regimen lines have no separate timestamps. The model does not represent later regimen changes, adherence or time-varying exposures.

### The PATCH model

Each case *i* = 1,*…, n* (n = 10,653) has a context vector *c*_*i*_*∈* ℝ^*p*^ ( *p* = 335 after preprocessing), a regimen vector *x*_*i*_*∈* {0, 1 }^*d*^ over *d* = 26 drug indicators and a binary outcome *y*_*i*_*∈* {0, 1 } (died/failure). PATCH is a *contextualized* logistic regression. A standard logistic regression uses one coefficient vector for all patients. PATCH generates the coefficients of each patient from that patient’s context, with one function learned from the whole cohort.

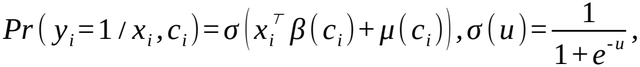

where *β* ( *c* )*∈ ℝ*^*d*^ is the patient’s vector of drug log-odds coefficients and *μ* ( *c* )*∈ ℝ* is the patient’s baseline (drug-free) log-odds of death or failure. Both *β* and *μ* change smoothly with patient context.

### Archetype factorization

PATCH constrains the personalized coefficients to low rank. A smooth map places each patient on the (*K* - 1)-simplex,

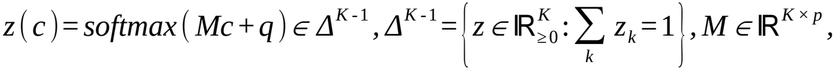

The encoder has an affine bias q. The loadings (the simplex coordinates above) combine *K* = 5 shared archetypes into the patient’s coefficients,

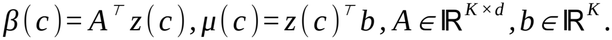

Row *a*_*k*_ of *A* is the drug-coefficient signature of archetype *k*, and *b*_*k*_ is its baseline log-odds. Substitution gives a convex mixture of *K* archetypal logit functions,

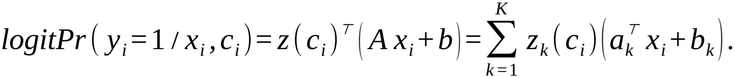

The full treatment-response model of patient *i* (drug coefficients *and* baseline risk) is therefore the *z* ( *c*_*i*_ )-weighted average of *K* archetype models. The loading *z* ( *c*_*i*_ ) gives the share of each archetype in the patient. The free parameters are *θ* =( *M, q, A, b* ), with dimension *K* ( *p* + *d* + 2 )= 5 × 363 = 1, 815.

### How the factorization shares information across patients

PATCH targets a personal coefficient vector *β*_*i*_*∈* ℝ^*d*^ for every patient. The raw data cannot identify this vector. Each condition gives one binary outcome under one regimen, so a free per-patient model would fit *n*×*d* ≈ 2.8 × 10^5^ coefficients to *n* observations. PATCH makes the target estimable under a low-rank assumption by sharing information across patients in three ways.

#### Low-rank pooling

*β* ( *c* ) stays inside the convex hull of the *K* shared signatures {*a*_*k*_ }. This reduces the cohort-wide coefficient surface from *n* × *d* to *K* × *d* values. Each archetype is fit from all patients who load on it, and each patient’s coefficients are a mixture of archetypes. A patient adds one observation to the archetypes that the patient’s context selects, and the patient’s coefficients come from those pooled archetypes. The pooling is toward a learned low-dimensional basis, not toward a single grand mean.

#### Smooth context sharing

Because *z* ( *c* )= *softmax* ( *Mc* + *q* ) is continuous in *c*, patients with similar context receive similar loadings and so similar *β*. A median-imputed feature enters *Mc* as the same constant for every patient, so the observed features of each patient set the loading.

#### Simplex balancing

Because *z* is restricted to the simplex, each loading is a fractional archetype membership. The load-balancing penalty below keeps all *K* archetypes in use, so the model uses the full basis.

As a result, the archetypes that a patient’s context selects supply the parts of *β*_*i*_ that one outcome cannot determine. PATCH builds each patient’s response model from a basis learned across the whole cohort. This sharing lowers the variance of *β* (*c*). It assumes that the true coefficient surface is approximately low-rank, and the reproducibility and external-validation analyses test this assumption. The identification limits are given below (*Identifiability and the positivity audit*).

### Estimation

The parameters minimize a penalized cross-entropy,

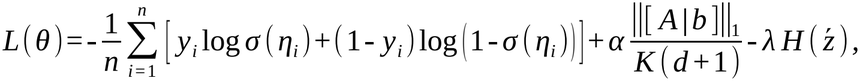

with linear predictor *η*_*i*_ = *z* (*c*_*i*_)^*⊤*^ (*A x*_*i*_ + *b*), mean archetype usage 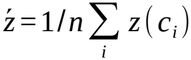 and Shannon entropy 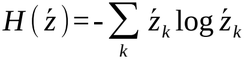. The first term fits the outcomes. The second term makes the archetype signatures and intercepts sparse and interpretable 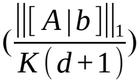. The third term rewards balanced archetype usage. *M* starts with small random weights, so the loadings start near-uniform on the simplex. *A* and *b* also start with small random weights. *z* (*c*) = *softmax* ( *Mc* + *q* ) has no separate temperature, because the learned scale of *M* sets its sharpness. We optimize full-batch with Adam^24^ (weight decay 0.001 on all parameters) for a fixed 2,000 updates (1,500 in the K sweep, the hyperparameter sweep, the nested comparison and the semi-synthetic benchmark, and 500 in the patient-grouped validation). We run six independent seeds and match the subtype mean drug-coefficient profiles of each seed to seed 0 with Hungarian assignment^25^ on cosine similarity (Supplementary Fig. S1c,d). For the historical assignment diagnostic in Supplementary Fig. S1a,b, we match subtypes to seed 0 by membership overlap, and its pairwise ARI needs no label matching. The nested comparison tunes K, the entropy weight and the archetype penalty, with the PATCH learning rate fixed at 0.01. The released code defines the candidate grid (scripts/34_fair_comparison.py). For numerical stability, we add 10^−9^ inside the logarithm of the entropy.

### Archetype balancing and choice of *K*

The entropy term - *λH* (ź) is the load-balancing penalty. It is smallest, and so gives the largest reward, when mean archetype usage is flat. At *λ* = 1.0 all five archetypes are populated, and at *λ* = 0 they collapse to four. Held-out AUROC changes little with the penalty (out-of-fold 0.794 at λ = 0 and 0.788 at λ = 1 in a 1,500-update sweep, Supplementary Fig. S5d). In a sweep over *λ ∈* {0, 0.3, 1, 3 }, the five clinical profiles are essentially unchanged for every *λ≥* 0.3 (in-sample AUROC 0.839 to 0.840, Supplementary Fig. S2a,b). Only at *λ* = 0 do the two good-prognosis responder subtypes merge. The fifth subtype therefore recurs at every tested positive weight, and *λ* = 1.0 is not a tuned choice. We selected *K* = 5 from the *K* = 4 *…* 8 sweep (Supplementary Fig. S2c) as the largest K with populated profiles (*≥* 3 %) before cross-seed reproducibility declines further (adjusted Rand index 0.54 at K = 5 and 0.37 at K = 6 in this three-seed sweep).

### From archetypes to subtypes

For description, we assign each patient to the dominant archetype, *subtype* (*i*)= *arg max*_*k*_*z*_*k*_ (*c*_*i*_), which gives five balanced groups. The five profiles reproduce more reliably than the hard partition. In the historical diagnostics on the observed culture-conversion refit, the mean adjusted Rand index is *≈* 0.52–0.58 (0.52 across six seeds, and 0.58 across six seeds in the died/failure model). Under 50 condition-level bootstrap refits of the died/failure model, each with a new seed, agreement with the reference assignment was lower (mean adjusted Rand index 0.27, range 0.14 to 0.40, per-subtype consensus 0.47 to 0.69), and the matched subtype drug-coefficient profiles kept a mean cosine similarity of 0.86 against 0.58 for unmatched pairs. Supplementary Fig. S1b gives the per-subtype assignment consensus.

### Feature-group attribution

For each feature group, we permute its columns across patients and record the change in subtype assignment (1 -adjusted Rand index). This change grows with the number of permuted features, so we report a total share and a per-feature share (change *÷* number of features). Each set of shares is normalized to sum to 100% across feature groups. We base conclusions on the agreement of the two shares (Table 2, Fig. 2c). Point shares average five permutations, and intervals are 2.5th to 97.5th percentiles over 50 permutation rounds.

### Individualized drug coefficients

The per-patient coefficient vector is β(c) = A^T^z(c). Within each subtype we compute raw, interaction and drug-specific views. The drug-specific view removes the uniform responsiveness gradient. For subtype s, δ_s_ = β_s_ − β, and we separate the across-drug mean from the residual drug-specific component. The variance partition assigns approximately 46% of interaction variation to the uniform gradient and 54% to drug-specific modification. Per-cell significance over the 5 × 26 grid uses a label-matched Hungarian bootstrap of 100 refits, a two-sided z test and Benjamini–Hochberg correction^26^. Of 130 cells, 23 are nominally significant, and only the rifampicin and drug-sensitive cell survives correction (Δβ = −0.43, q < 0.001). The cells are correlated because they share archetype signatures and loadings, so we compare the count of nominal cells with a rotation null. We estimate the correlation matrix R with Ledoit–Wolf shrinkage and draw 20,000 statistics from N(0,R). The null mean is 6.5 and its standard deviation is 3.6. The one-sided empirical p is the fraction of null draws at or above the observed count of 23, approximately 0.0007. We therefore interpret the atlas and the literature triage as hypothesis generation, not as confirmation of treatment effects. The literature categories were assigned post hoc with the model results visible. Atlas contrasts compare the mean fitted coefficients in each context group with its complement. They include signal carried by correlated context features and are not isolated tests of one feature. Forty condition-row bootstrap refits (learning rate 0.02, L1 penalty 0.002 and no entropy penalty) give an unadjusted sign-stability screen, (1 + contrasts opposite the bootstrap-mean sign)/(1 + valid contrasts) < 0.05.

### Semi-synthetic effect-recovery benchmark

To test whether the archetype factorization improves effect *recovery*, and not only discrimination, we built semi-synthetic data with known ground-truth effects on the real context matrix *C*, with three replicates per regime (Supplementary Fig. S7). In a multi-drug ablation, a low-rank ground-truth effect surface *β*^*^( *c* ) generates outcomes from the observed regimens. We compare PATCH (*K* = 5) with an unrestricted contextualized logistic regression (dense linear varying coefficients, no archetype factorization) on held-out *β*-recovery RMSE across training-set sizes (1,500–7,458). In a single-treatment comparison, a confounded binary treatment with a heterogeneous effect *τ* ^*^( *c* ) (low-rank and nonlinear regimes) generates outcomes. We compare PATCH with S-, T- and X-learners^27^ and with a random-forest T-learner as a causal-forest proxy^28,29^ on individual-effect recovery (PEHE, probability scale, 5,000 training patients).

PATCH has lower *β*-recovery error than the unrestricted model at every training size ( *β*-RMSE 0.22 vs 0.70 at n = 7,458 and 0.38 vs 1.50 at n = 1,500). It also has the lowest PEHE under the low-rank ground truth (0.044, vs 0.047 for the causal-forest proxy and 0.082–0.209 for the metalearners). Under a nonlinear ground truth, PATCH ranks third of five, behind the causal-forest proxy and the S-learner (0.091, vs 0.076 for the causal-forest proxy and 0.081–0.224 for the metalearners). The low-rank arm favors the factorized estimator by construction, and the nonlinear arm tests the estimator outside that assumption.

### Identifiability and the positivity audit

Treatment in this registry is observational and mostly follows drug-susceptibility testing. *β* ( *c* ) therefore estimates the context-conditioned treatment effect only under no unmeasured confounding given *c and* under positivity,^30^ and this registry does not guarantee either condition. The low-rank archetype structure reduces variance and adds no adjustment beyond conditioning on *c*. PATCH is therefore not a causal model, and causal estimation is outside the scope of this study. We audit positivity in each cell through the receipt fraction *π*_*s, j*_ of drug *j* in subtype *s*. Of 130 cells, 61 fall in the marginal receipt band 0.1 ≤ *π*_*s, j*_ ≤ 0.9 and 69 are near-deterministic (for example, antiretrovirals and co-trimoxazole are below 0.10 in every subtype). In near-deterministic cells, almost no counterfactual comparator exists, and *β* is extrapolated, not identified. This audit is marginal. In the patient-grouped pipeline, when receipt of each of the 26 regimen components was predicted from context and the other components, receipt was almost fully determined (median AUROC 0.97), and no component met a conditional overlap criterion (predicted receipt between 10% and 90% in at least half of conditions and an effective sample size of at least 50 in each arm). In that pipeline, 104 of the 130 cells met a marginal support threshold and 37 of these had full-pipeline bootstrap intervals excluding zero. We therefore read *β* ( *c* ) as a hypothesis in every cell.

### Validation

Validation used an out-of-fold model ladder (models of increasing complexity, Supplementary Fig. S5c) with five-fold cross-validation and bootstrap confidence intervals, cross-seed and bootstrap subtype consensus with the adjusted Rand index and profile stability, a temporal hold-out (training through 2020, testing in 2021 or later) and leave-one-country-out generalization. The historical temporal and country splits used condition records and regimen-line died/failure outcomes, with no patient-overlap checks. The temporal sensitivity analysis fit imputation, scaling and categorical encoding on training rows. Country preprocessing was global. Each test country needed at least 200 records and both outcome classes, and the reported AUROC range covers countries with at least 30 events. Country 95% CIs come from a bootstrap of held-out records (2,000 draws, fixed predictions, single-class draws excluded). This leakage check left the held-out-time AUROC almost unchanged (0.766 versus 0.767). A separate historical comparison used 1,500-update fits and nested five-fold by three-fold cross-validation over K = 5, 8 or 10, the load-balancing weight and the archetype L1 penalty, with comparison on held-out outer folds. The concatenated logistic baseline tuned its regularization strength. These historical ladder and tuning analyses used globally preprocessed context and condition-level folds, not patient-grouped folds, and coded conditions without a recorded death or failure as non-events. The two models had similar AUROC point estimates (PATCH 0.792, tuned, modal K = 8, versus 0.795 for the baseline) with overlapping confidence intervals (Supplementary Fig. S5c,d). We assessed the calibration of PATCH and of the concatenated logistic baseline out of fold (Brier scores 0.114 and 0.113, Supplementary Fig. S5e,f). We report AUROC by country, separating countries with at least 30 events. The primary assessed-outcome analysis included 9,647 condition records from 9,481 patients with a final registry outcome of Died/Failure versus Cured/Completed. It excluded other outcomes and did not require culture positivity. Its regimen vector is the earliest valid nonempty regimen under the registry start fields, whereas the historical analyses use the first regimen line in record order. The prespecified secondary endpoint, observed sustained culture conversion, was assessed in conditions with a positive culture at or before treatment start (8,979 conditions from 8,770 patients), and the event was a later negative culture with no subsequent positive (3,416 conditions). Supplementary Data 1 reports a fixed-horizon day-60 culture sensitivity analysis. C-only, X-only, concatenated logistic regression and PATCH used the same patient-grouped five-fold splits within each of five fixed repeats (seeds 42, 0, 1, 2 and 3), with train-only preprocessing. PATCH used K = 5, 500 full-batch Adam updates, entropy weight 1, learning rate 0.01, weight decay 0.001 and a mean full-archetype-tensor L1 penalty of 0.0005. All logistic baselines used a fixed C = 0.1. To check profile recovery on this cohort, we also refit PATCH (K = 5, entropy weight 1, 2,000 full-batch updates) to all 9,647 conditions (279 context features and 26 regimen indicators after preprocessing) under six initializations. Across the 15 seed pairs of these refits, the coefficient surfaces had a median cosine similarity of 0.92 (minimum 0.91), the ordering of the five profile event rates was the same in every pair, and hard assignments had a median adjusted Rand index of 0.36. Mean AUROC is the average of the repeat-specific pooled out-of-fold AUROCs. The AUROC of every repeat is in Supplementary Data 1. The paired 95% CI used 1,000 patient-cluster bootstrap resamples of those predictions, without refitting.

### External validation (Brazil/SINAN)

We pooled the public DATASUS/SINAN tuberculosis annual notification files for 2015–2019 (confirmed pulmonary cases with an outcome of cure or died/failure, n = 298,900). The registries share only part of the context, so we defined a harmonized feature space common to both (class-based rifampicin-resistance proxy, HIV, diabetes, baseline smear, age, sex and case type (new case or other)) and a harmonized first-line regimen. We fit a harmonized PATCH model with only these features on TB Portals and transferred it to Brazil. A later rebuild from the five source files reproduced the 298,900 cases exactly. In a stricter sensitivity analysis in the patient-grouped pipeline (corrected field coding, cases notified post mortem excluded, 296,079 cases, no regimen assigned and preprocessing fit on TB Portals only), the profile score had AUROC 0.724 (0.723 to 0.731 across seven seeds) against 0.730 for a seven-feature logistic model and 0.549 for resistance class alone, and the HIV-enriched profile was the highest-risk profile in both registries in five of seven seeds. Missing HIV status and baseline smear were set to the SINAN cohort mean, and unrecorded values of the other indicators were coded 0. We assigned the standard first-line regimen to every Brazilian patient. In this population, 0.5% had recorded rifampicin resistance. This analysis tests prognostic transfer, not transfer of treatment effects. We report (i) held-out died/failure AUROC in Brazil and (ii) per-subtype risk after applying the context-to-subtype map learned in TB Portals to Brazil. SINAN is public, de-identified surveillance data, and we report only aggregate results.

### Decision-curve analysis

Net benefit^31^ for targeting intensified monitoring was computed as TP/n − (FP/n) × t/(1 − t) at risk thresholds t from 2% to 50% in steps of 1% and averaged over the 10–30% band. Internal curves (Fig. 6) used five-fold stratified out-of-fold predictions from the K = 5 PATCH model (2,000 full-batch updates, entropy weight 1) and from a logistic regression on resistance class alone. Supplementary Fig. S6 adds an out-of-fold logistic regression on the seven features shared with the Brazilian registry. Patients flagged per 1,000 are reported at a 20% threshold. For the external curves, each model was trained on all TB Portals cases using the seven shared features, with recorded rifampicin resistance as the resistance-class input, and applied unchanged to SINAN.

### Statistics and reproducibility

No statistical method was used to predetermine sample size. We analyzed every case that met the inclusion criteria (TB Portals, n = 10,653, and SINAN, n = 298,900). Exclusions are described in the Cohort, Validation and External validation sections. The study is observational, with no intervention, randomization or blinding. Treatment was assigned in routine care, which is the basis for the confounding-by-indication and positivity cautions above. The subtype-by-drug z tests are two-sided, and the rotation-null test is one-sided. We controlled the false-discovery rate across the 130 subtype × drug tests with the Benjamini–Hochberg method, and intervals are bootstrap intervals unless stated otherwise (Wilson intervals in Fig. 2a, permutation percentile intervals in Fig. 2c and a Hanley and McNeil interval in Supplementary Fig. S5a). We evaluated reproducibility with six independent random initializations (cross-seed adjusted Rand index and per-subtype consensus), with out-of-time and leave-one-country-out transfer within TB Portals, and with external transfer to the independent SINAN registry. We used the TRIPOD+AI checklist for reporting. Further details of the study design are in the Reporting Summary.

### Software

PATCH is implemented in Python (*≥*3.10, run on 3.11) with PyTorch^32^ (2.12.0 for the historical analyses and 2.4.0 for the patient-grouped validation). We train the model full-batch with Adam on the penalized cross-entropy objective above. Subtype geometry, baselines and embeddings use scikit-learn^33^ (1.5.1), umap-learn (0.5.6)^34^, SciPy (1.17.1 and 1.15.3, respectively), NumPy (1.26.4) and pandas (2.2.2). Figures use Matplotlib (3.9.1) and Plotly (6.8.0). The repository records the exact versions of both environments.

### Use of AI tools

Large language model assistants (Claude Code, Anthropic, and Codex, OpenAI) were used from June 2024 to December 2026 to help write and test analysis code, check reported numbers against aggregate outputs and help edit the writing of the manuscript. The authors checked all code, outputs and text and take full responsibility for the content.

## Supplementary information

Supplementary Figures S1–S7 are referenced in the text and provided as a separate Supplementary Information file. Supplementary Data 1 gives aggregate performance for every endpoint, model and seed.

## Acknowledgements

Data were obtained from the TB Portals (https://tbportals.niaid.nih.gov), which is an open-access TB data resource supported by the National Institute of Allergy and Infectious Diseases (NIAID) Office of Cyber Infrastructure and Computational Biology (OCICB) in Bethesda, MD. These data were collected and submitted by members of the TB Portals Consortium (https://tbportals.niaid.nih.gov/Partners). Investigators and other data contributors that originally submitted the data to the TB Portals did not participate in the design or analysis of this study.

## Declarations

### Ethics approval and consent to participate

This work is a secondary analysis of de-identified data and involved no intervention. Under the US Common Rule (45 CFR 46.102), analysis of de-identified data with no access to identifiable private information is not human subjects research, and institutional review board approval was not required. The NIH TB Portals data are de-identified and were accessed under a Data Use Agreement. The Brazilian SINAN/DATASUS tuberculosis notifications are publicly available, de-identified surveillance data. No identifiable private information was accessed. Informed consent was not required because the data were de-identified, and the study followed the Declaration of Helsinki.

### Data availability

The NIH TB Portals data are governed by a Data Use Agreement and cannot be redistributed under its terms. Approved researchers can request the clinical data through a Data Access Request on the NIAID clinical data portal (https://accessclinicaldata.niaid.nih.gov) and the genomic and imaging data through a request form, both described on the NIH TB Portals site (https://tbportals.niaid.nih.gov). The Brazilian SINAN tuberculosis notification files for 2015 to 2019 (TUBEBR15 to TUBEBR19) are public surveillance data, available through the DATASUS file transfer service (https://datasus.saude.gov.br). Only aggregate results are reported here.

### Code availability

PATCH and the full analysis pipeline are available at https://github.com/ethanwu2011/contextualized-tb-v2 under the MIT License, including the historical profile analyses and the patient-grouped validation pipeline. The file docs/MANUSCRIPT_MAP.md maps each result to its code, and reproducibility/historical_manuscript holds the script versions and package list behind the historical values. Because the TB Portals data cannot be shared, the repository generates a synthetic dataset that reproduces the schema and runs a small end-to-end example. All synthetic results are clearly labeled and must not be interpreted as real findings.

### Author contributions

E.W. conceived and designed the study. E.W. and C.N.E. developed the analysis pipeline, performed the analyses, and wrote the manuscript. N.H., V.G. and K.P. provided some technical support on analysis. B.J.L. and E.P.X. supervised the work and critically revised the manuscript. M.S. and E.W. provided clinical and infectious disease guidance, and E.P.X. and B.J.L. provided machine-learning guidance. B.J.L. and E.P.X. provided project oversight as corresponding authors. All authors reviewed and approved the final manuscript.

