## Supplemental File for "PATCH: Patient-specific Archetypal Treatment-effect Contextualization of Heterogeneity in Tuberculosis"

### Supplementary Information

This document contains Supplementary Figures S1–S7, referenced in the main text. All panels are computed on the analysis cohort (TB Portals, n = 10,653 cases) unless stated otherwise; Supplementary Figs. S1a,b and S2c use observed culture conversion, and the external-validation panels use the Brazilian SINAN registry (n = 298,900). Only aggregate results are reported, consistent with the governing Data Use Agreements. Panels use the short subtype names given with Table 1 of the main text. Supplementary Data 1, provided as a separate file, gives aggregate performance for every endpoint, model and seed.

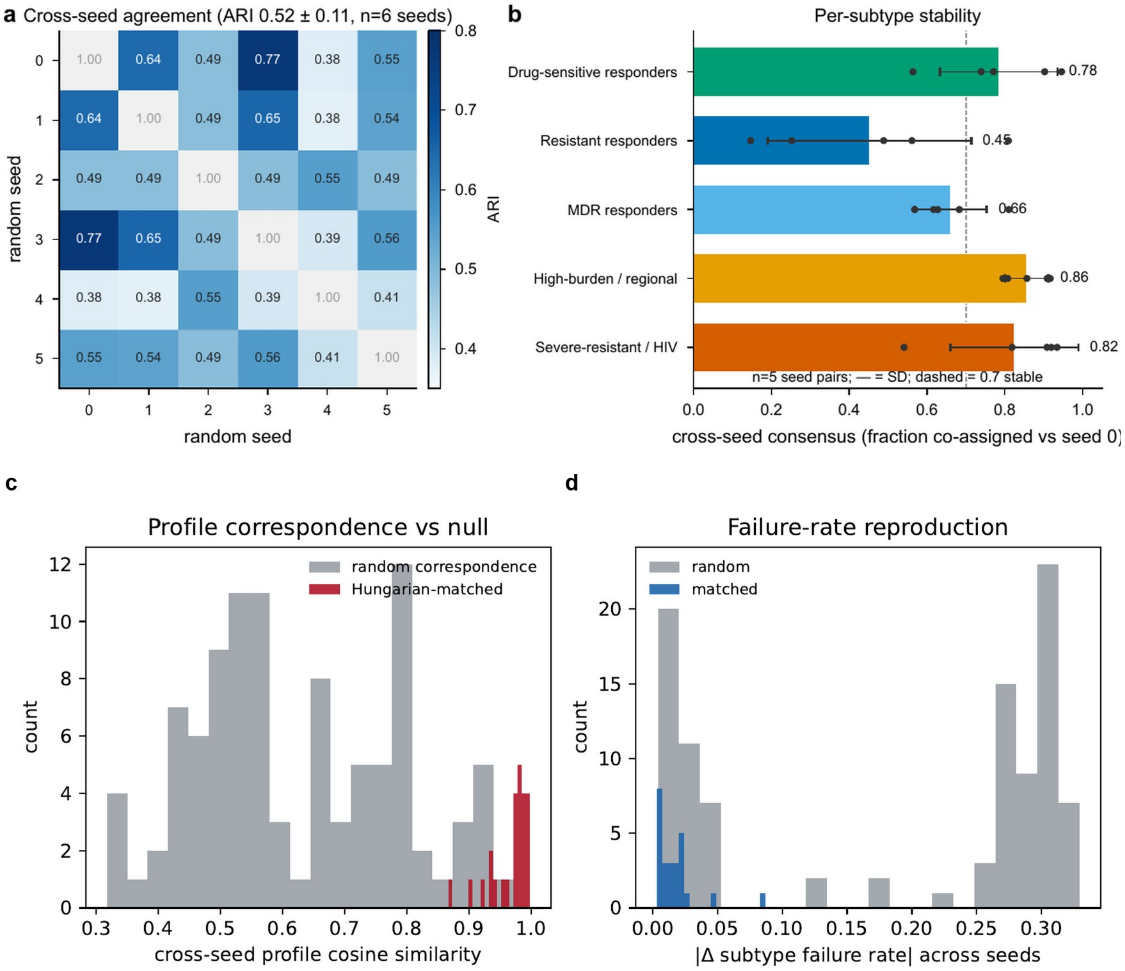

Supplementary Figure S1. Reproducibility across random initialisations. (a, b) Assignment in the observed culture conversion refit. Full-cohort PATCH was refit under six independent random initialisations ($K = 5$). Shown are the pairwise cross-seed adjusted Rand index (ARI) matrix (a) and assignment consensus (b) after membership-overlap matching to seed 0. Patient-level assignment is moderately stable (mean ARI 0.52, pairs 0.38 to 0.77, against 0.58 across six seeds in the died/failure model), boundary patients shuffle between adjacent profiles, and the mixed-spectrum resistance responder subtype shows the lowest consensus ($\approx 0.45$). (c, d) Profile correspondence for the death/failure model. We refit $K = 5$ on six seeds, form each seed’s five subtype mean drug-coefficient profiles, and Hungarian-match every seed to the reference. (c) Cross-seed profile cosine similarity. Hungarian-matched pairs (red) agree far more than random correspondence between non-matched profiles (grey), mean 0.97 versus 0.62. (d) Matched subtype died-or-failure rates reproduce to a mean absolute difference of 0.017 (versus 0.183 under random correspondence). In every one of the five seed-to-reference comparisons the Hungarian pairing is the unique optimum among all 120 possible bijections, within these fitted solutions. This descriptive comparison does not adjust for selecting the optimal match.

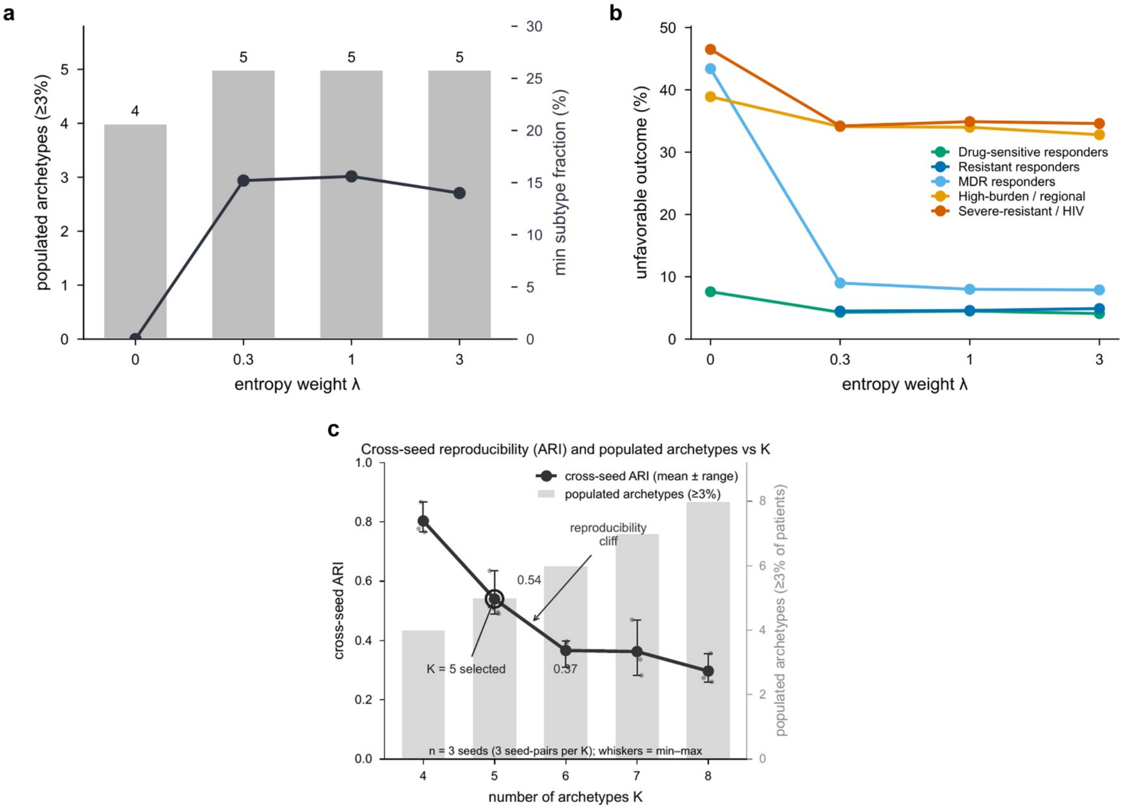


Supplementary Figure S2. Choice of the entropy weight $\lambda$ and the number of archetypes $K$. (a, b) Sensitivity to the entropy (load-balancing) weight $\lambda$. Sweep over $\lambda \in \{0, 0.3, 1, 3\}$. The five clinical profiles are essentially unchanged for every $\lambda \geq 0.3$ (in-sample AUROC 0.839 to 0.840, against 0.836 at $\lambda = 0$, not plotted). Only at $\lambda = 0$ do the two good-prognosis responder subtypes merge into a single dominant mode. At $\lambda = 0$ the four points in panel b are shown by archetype index and are not matched to the $\lambda = 1$ profiles. The penalty therefore controls the balance of the partition, not the identity of the profiles, and the fifth subtype recurs at every tested positive weight. (c) Selection of $K$. Sweep over $K = 4$ to 8 (three seeds each), using observed culture conversion and full-cohort fits, showing the number of populated archetypes (≥3% usage) and cross-seed ARI. K = 5 is the largest K before cross-seed reproducibility declines further (ARI 0.54 at K = 5 and 0.37 at K = 6), chosen on reproducibility rather than accuracy.

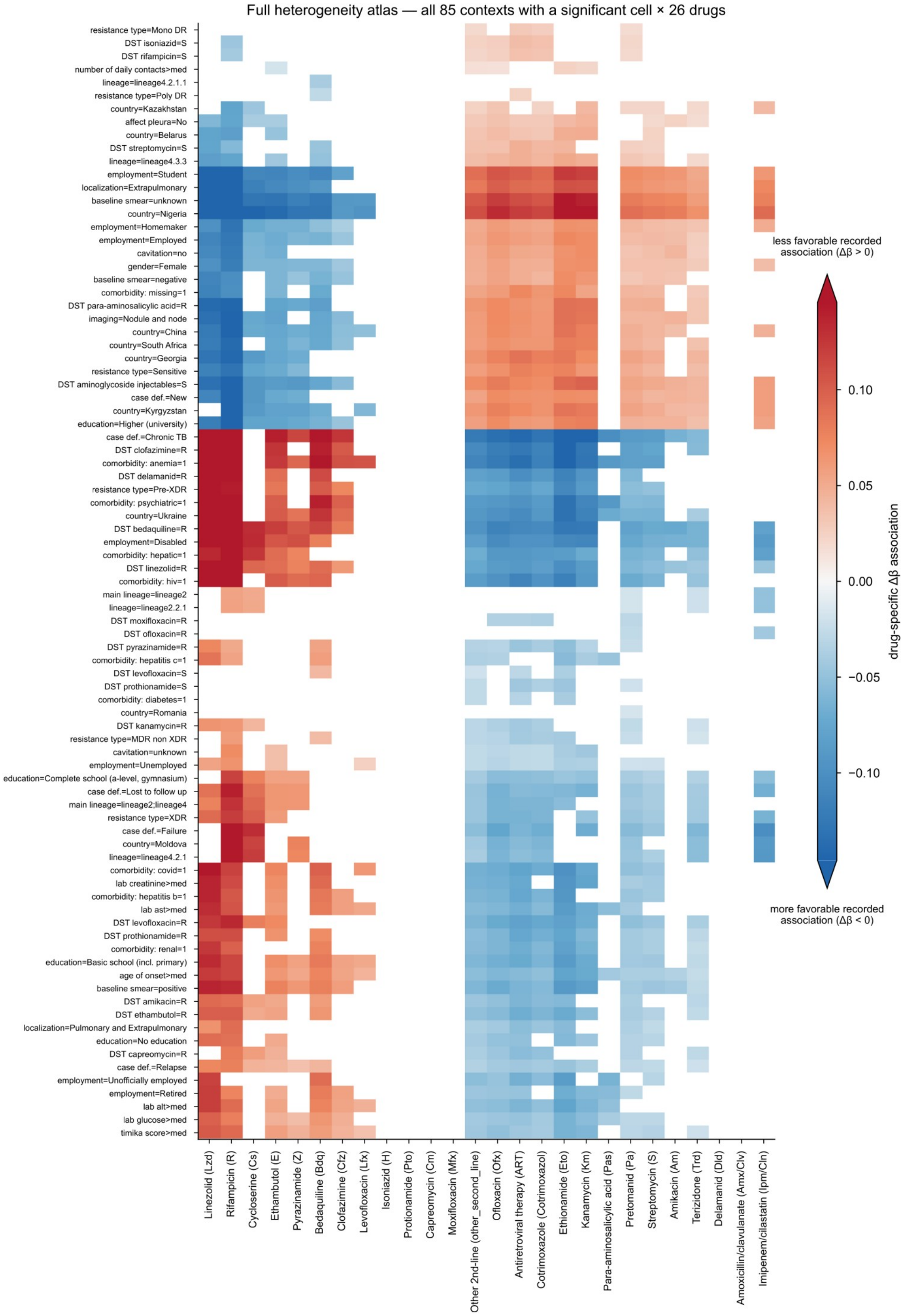


Coloured cells = bootstrap-significant (1035/2210); white = n.s. · 40-resample percentile test, unadjusted. Colour clipped at 98th pct of |Δβ|.

DST results coded =R (resistant) / =S (susceptible)

Supplementary Figure S3. Drug-centered context-conditioned coefficient-contrast atlas $\Delta\beta(C)$. Clustered heatmap of the drug-centered coefficient contrasts across all drugs and context indicators with at least one screen-positive cell, a companion to the raw atlas in main-text Fig. 4a. Blue indicates a more favorable recorded association and red a less favorable recorded association. The atlas shows how drug-specific coefficients vary across patient context.

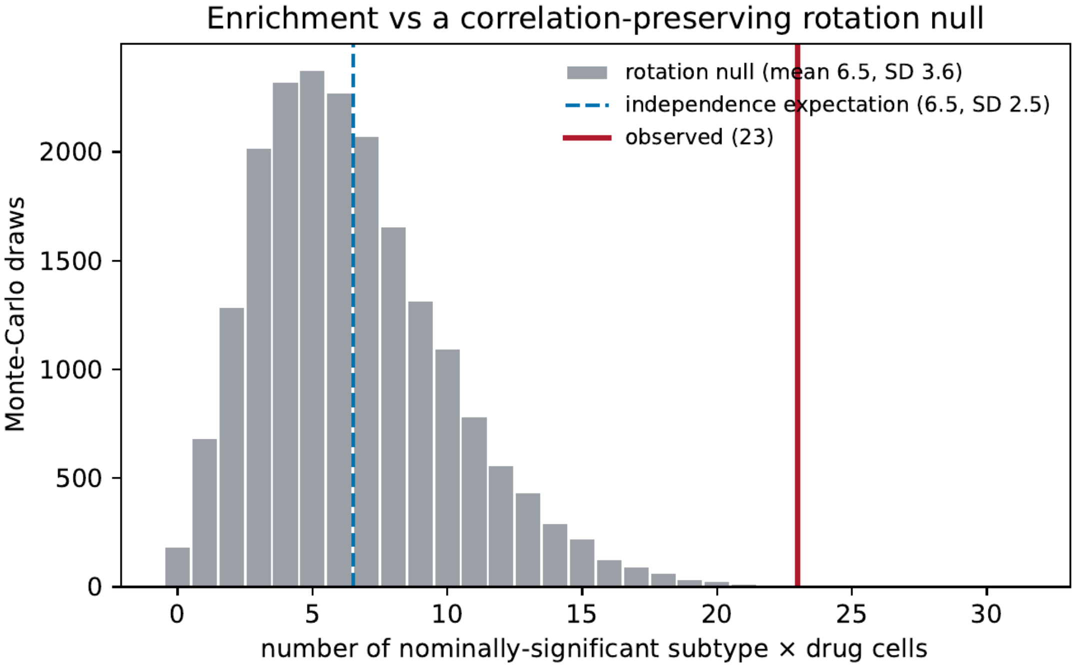


Supplementary Figure S4. Collective enrichment against a correlation-preserving rotation null. The 23 nominally-significant subtype × drug effects (of 130 tested) are benchmarked not against a binomial/independence expectation but against a rotation null that preserves the cells’ correlation structure. Because every cell is read off the same archetype signatures $A$ and loadings $z(c)$, the cell-level statistics are correlated. We estimate that correlation from the standardized bootstrap residuals (Ledoit–Wolf shrinkage) and draw the 130-vector of statistics from $\mathcal{N}(0, \mathrm{R})$ under a zero-effect mean (20,000 Monte-Carlo draws). The null mean matches the binomial expectation (6.5), but its variance is inflated 2.1× (SD 3.6 versus 2.5 under independence, blue dashed). The observed count (23, red) lies 4.6 standard deviations into the tail (empirical $p \approx 0.0007$), so the collective drug-specific enrichment is not an artefact of testing many correlated cells.

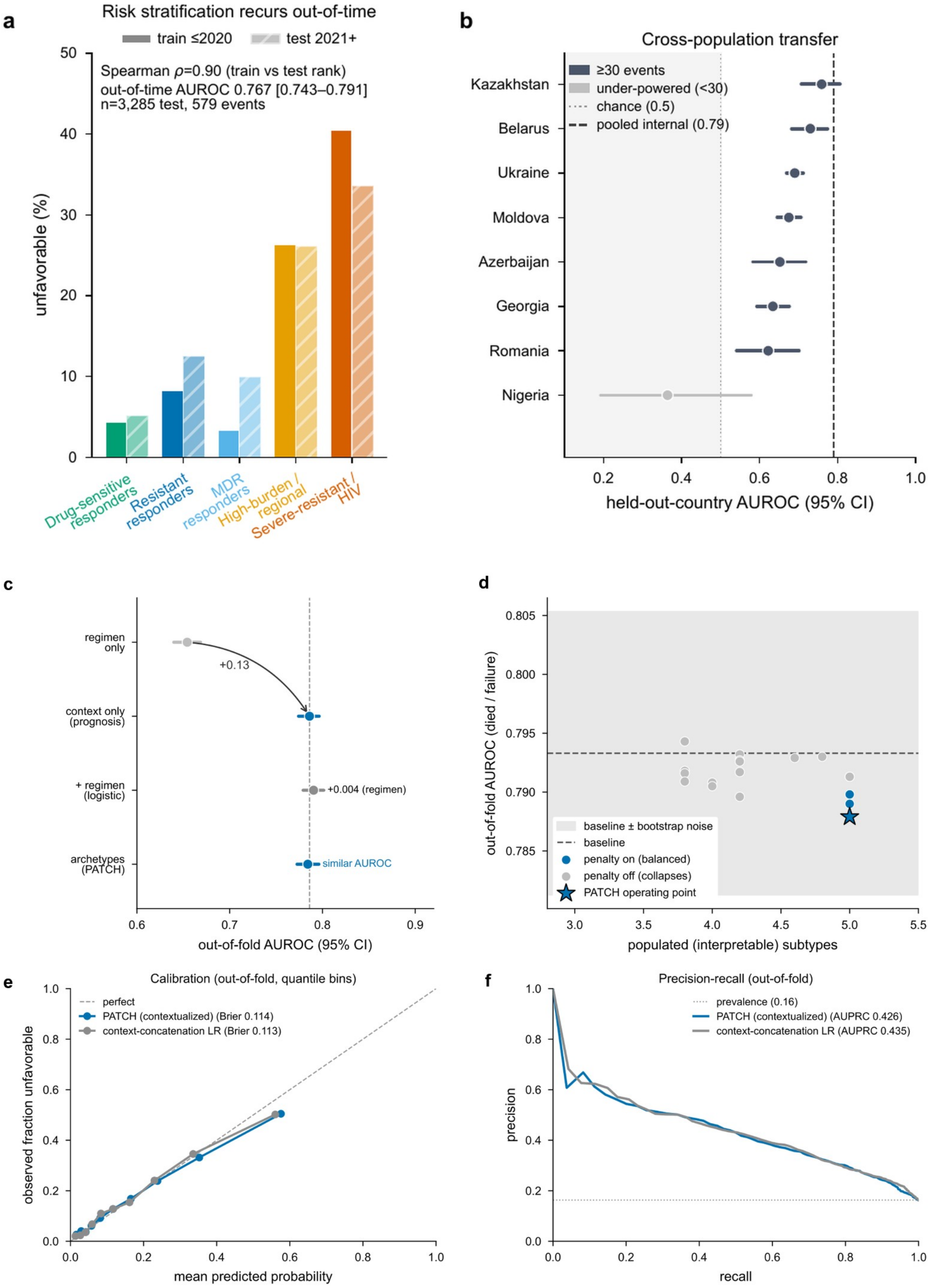


Supplementary Figure S5. Internal performance and generalization. (a) Temporal hold-out, trained on cases registered $\leq 2020$ and applied to cases registered in 2021 or later (held-out-time AUROC 0.767, 0.766 under a refit of imputation, scaling and categorical encoding on training rows only). The interval printed in panel a (0.743 to 0.791) is the Hanley and McNeil 95% interval for this AUROC. (b) Leave-one-country-out transfer, with per-country held-out AUROC (≥30 events: 0.62–0.76, median 0.68). Subtype rates are compared temporally; country validation evaluates discrimination. (c, d) Accuracy–interpretability frontier. Out-of-fold discrimination on recorded died/failure for a model ladder (c) and an exploratory hyperparameter sweep (d). A separate historical nested comparison gave similar point estimates (tuned PATCH with modal K

= 8, 0.792, against 0.795 for the baseline, overlapping bootstrap CIs, paired-bootstrap fraction of PATCH at or above baseline 0.12). The baseline is concatenated logistic regression. These analyses used globally preprocessed context and condition-level folds. (e, f) Out-of-fold calibration and precision–recall for PATCH and the concatenated logistic-regression baseline. Both models are well calibrated across the risk range (Brier scores 0.114 and 0.113). Calibration is reported for the internal cohort, and absolute risks transferred to Brazil are not recalibrated.

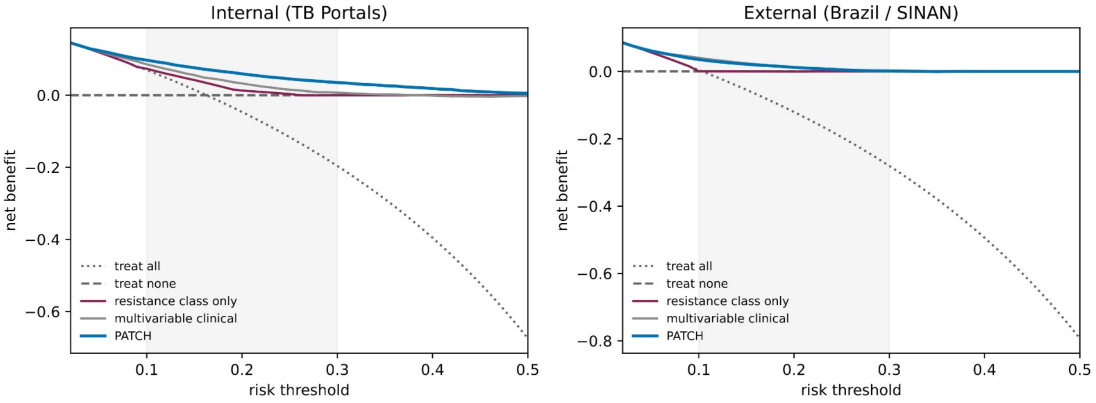


Supplementary Figure S6. Decision-curve analysis against a realistic comparator, internally and externally. Net benefit versus risk threshold for targeting intensified monitoring, comparing PATCH, a plain multivariable clinical logistic model on the seven harmonized features (a realistic comparator), and resistance-class-only stratification. (Left) Internal TB Portals cohort (out-of-fold, full 335-feature PATCH). PATCH retains a net-benefit advantage over the realistic multivariable model (≈0.025 across the 10–30% band), larger over resistance class alone (≈0.039). (Right) External Brazilian (SINAN) cohort (models trained on TB Portals and transferred, harmonized 7-feature PATCH). The harmonized PATCH and the plain multivariable logistic show similar net benefit, indicating the transportable clinical value is the multimodal risk ordering rather than the archetype structure. Resistance class alone is near-uninformative in the Brazilian cohort, where 0.5% had recorded rifampicin resistance.

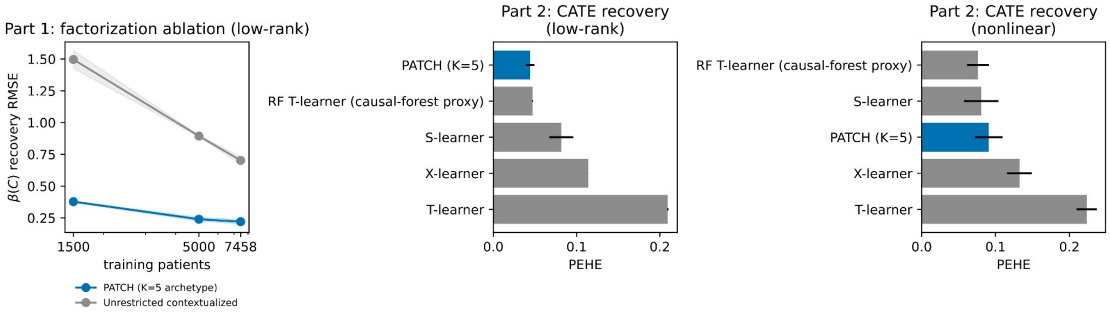


Supplementary Figure S7. Semi-synthetic effect-recovery benchmark. Effects are benchmarked directly (not via outcome-AUROC) on data built from the real context matrix C with known ground-truth heterogeneous effects and confounding by observed context only (no unmeasured confounding) (three replicates, error bars ±1 s.d.). (Left) Archetype-factorization ablation. With a low-rank ground-truth effect surface, PATCH ($K = 5$) recovers the per-patient effect vector $\beta(C)$ with 3–4× lower RMSE than an unrestricted contextualized regression (dense linear varying coefficients, no factorization), and the advantage grows as training data become sparse. (Middle, right) CATE recovery (PEHE, lower is better, 5,000 training patients) for a single confounded treatment under a low-rank and a nonlinear ground truth, comparing PATCH against S-, T-, and X-learners and a random-forest T-learner as a causal-forest proxy. PATCH attains the lowest error under the low-rank ground truth and ranks third of five under the nonlinear one, behind the causal-forest proxy and the S-learner.
